# Photoplethysmography Indices of Vascular Function and Their Cardiometabolic Correlates in the Context of Vascular Aging

**DOI:** 10.64898/2026.12.27.26371536

**Authors:** Dmitry Provotorov, Tatiana Mirskaya, Natalia Ivanova, Lyudmila Lysenko

## Abstract

**Background/Objectives:** Metabolic abnormalities and changes in the vascular wall can remain asymptomatic for years. We tested whether an adverse biochemical profile in apparently healthy adults was associated with signs of premature vascular aging on finger photoplethysmography (PPG).

**Methods:** This cross-sectional study included 166 apparently healthy residents of Karelia (northwestern Russia) aged 40–59 years (122 women and 44 men). We compared AngioCode-322 PPG indices with the manufacturer’s age-specific reference values and examined associations with biochemical markers of cardiometabolic risk, inflammatory markers, blood pressure, and smoking. We compared estimated vascular age with chronological age and with the value expected for age and sex.

**Results:** The stiffness index showed no age-related increase in the full sample, contrary to the reference data. It correlated negatively with age in women (r = −0.21) and positively in men (r = 0.33). Estimated vascular age averaged 3.60 years above chronological age in women and 6.21 years below it in men. The reflection index correlated positively with blood pressure. No PPG index correlated significantly with the triglyceride–glucose index or non-high-density lipoprotein cholesterol. The inverse associations of uric acid and creatinine with vascular age lost significance after adjustment for age, sex, and their interaction. Adding any one of the four biochemical measures increased the model’s R^2^ for vascular age by at most 0.45 percentage points. We found no convincing associations with inflammatory markers. Among current smokers (n = 26), smoking duration correlated positively with the difference between estimated and expected vascular age (r = 0.510) and smoking intensity with blood pressure (r = 0.54– 0.56).

**Conclusions:** Our findings did not support the expected association between an adverse biochemical profile and more pronounced signs of vascular aging on PPG. Sex should be considered when interpreting age-related patterns in PPG indices. A relatively favorable PPG profile does not rule out metabolic abnormalities or premature vascular aging.

## 1. Introduction

Many of the processes underlying cardiovascular disease (CVD) remain asymptomatic but can be detected through an unfavorable biomarker profile. In our earlier study of apparently healthy adults, dyslipidemia and unfavorable values of insulin resistance markers were common [1]. Despite the high prevalence of dyslipidemia, the lipid profile was broadly consistent with population estimates [2]. Imaging can likewise reveal asymptomatic vascular disease. Using carotid and femoral ultrasound and coronary computed tomography (CT) angiography, Bundgaard et al. (2026) [3] detected subclinical atherosclerosis in 57.1% of 16,808 adults aged 18–70 years with no prior diagnosis of atherosclerotic CVD.

An important question is how closely metabolic abnormalities and vascular changes are related while both are still clinically silent. A higher triglyceride–glucose index (TyG) has been associated with greater carotid intima–media thickness (IMT) [4]. A. Vallée (2022) [5] found that a higher stiffness index measured by finger photoplethysmography (PPG) was independently associated with several biochemical and hemodynamic variables, including triglyceride and cystatin C concentrations and mean arterial pressure (MAP).

In our earlier study of apparently healthy middle-aged adults, TyG, non-high-density lipoprotein cholesterol (non-HDL), uric acid, and MAP formed a group of interrelated cardiometabolic measures that showed no convincing associations with markers of systemic inflammation [1]. A logical next step was to examine the vascular phenotype of these participants.

The mechanical properties of the arterial wall depend largely on the composition and spatial organization of the extracellular matrix, particularly elastin and collagen [6]. Chronic hyperglycemia can damage the vascular wall through nonenzymatic glycation of proteins and the formation of advanced glycation end products (AGEs) [7]. Arterial elasticity also depends on smooth muscle tone, which is regulated in part by endothelial nitric oxide [8].

Duplex ultrasound of the carotid and femoral arteries [3,9] and coronary CT angiography [3,10] can detect structural changes in the vasculature. Finger PPG offers a rapid, noninvasive way to assess arterial function indirectly. Features of the pulse waveform and its derivatives reflect arterial stiffness, wave reflection, and peripheral vascular tone [11]. In healthy adults, the stiffness index (SI) correlated with carotid IMT (r = 0.37), but the association did not persist after adjustment for age, sex, MAP, and waist-to-hip ratio (WHR) [12]. The aging index (AGI), calculated from the second derivative of the photoplethysmogram, showed a weak association with carotid IMT (β = 0.047) [13]. In a prospective study, PPG-derived SI was associated with incident CVD and mortality [14]. In middle-aged and older Japanese women, the d/a peak amplitude ratio of the second derivative was independently associated with cardiovascular mortality [15]. PPG may also help identify early vascular aging (EVA) indirectly [16].

Early vascular aging (EVA) refers to structural and functional changes in the arteries that are more pronounced than expected for a given age [17]. One of its key markers is increased arterial stiffness, assessed primarily by carotid–femoral pulse wave velocity (cfPWV) [17,18]. Both SI [19] and heart rate-adjusted AGI [20] correlate with cfPWV. Tuktarov et al. (2020) [16] proposed AGI as an indirect marker of the EVA phenotype because it was the most informative PPG measure of vascular aging in their study. Since Tuktarov et al. (2020) [16] studied only men, it is of interest to compare the associations of PPG indices with age and cardiometabolic risk factors in both sexes.

We aimed to characterize PPG indices of vascular aging in apparently healthy middle-aged adults, compare them with age-specific reference values, and examine their associations with biochemical markers of cardiometabolic risk, inflammatory markers, and smoking. Based on the concept of EVA, we hypothesized that participants with an adverse biochemical profile would show more pronounced signs of vascular aging on PPG than expected for their age and sex.

## 2. Materials and Methods

### Study design and participants

This cross-sectional study included 166 apparently healthy middle-aged volunteers (44 men and 122 women) who lived in the Republic of Karelia and had PPG data available. Examinations took place at the Centre for Biomedical Research of the Karelian Research Centre of the Russian Academy of Sciences in Petrozavodsk, Russia. We recruited a convenience sample of volunteers who responded to study announcements, including those in the media. To facilitate analyses by age and sex, we made a particular effort to recruit men aged 50–59 years, the smallest age–sex subgroup. No a priori sample size calculation was performed.

Participants were eligible if they had no prior diagnosis of hypertension, diabetes mellitus, or chronic kidney disease and did not regularly take antihypertensive, glucose-lowering, or lipid-modifying medications. Exclusion criteria were an acute infection in the 2 weeks before examination, alcohol dependence, pregnancy, and breastfeeding. We classified participants as apparently healthy if they met these criteria, assessed primarily by questionnaire, and rated their health as satisfactory. The study did not include a diagnostic workup for chronic diseases.

We followed the STROBE recommendations for reporting cross-sectional studies [21].

### Anthropometry, questionnaire, and blood pressure measurement

We measured body weight to the nearest 0.1 kg on a VMEN-200 electronic scale (TVES, Russia). Height was measured with a stadiometer and waist circumference (WC) and hip circumference (HC) with a measuring tape, all to the nearest 0.5 cm. At a single visit, we took three blood pressure (BP) readings with an automated M2 Eco RU monitor (Omron, Japan). We calculated body mass index (BMI) as weight (kg) divided by height squared (m^2^) and WHR as WC divided by HC. From systolic (SBP) and diastolic (DBP) blood pressure, we calculated MAP = DBP + 0.42 × (SBP − DBP) [22]. These BP readings were not used to diagnose hypertension.

Participants completed a self-administered questionnaire covering medical history and smoking status. Based on their responses, we classified them as current, former, or never smokers. Those with unclear smoking status were excluded from analyses of smoking. Current and former smokers reported how long they had smoked and how many cigarettes they smoked per day. Former smokers also reported the time since quitting. We analyzed smoking duration in former smokers as a continuous variable when exact durations were available and as a categorical variable (<5 and ≥5 years) when combining exact and categorical responses.

### Finger photoplethysmography

After 10 min of seated rest, participants remained seated with their dominant hand at heart level. We recorded 30 valid pulse waves from the index finger using an AngioCode-322 (ZMT LLC, Russia) (signal level 4–60, pulse filling index >1%). We analyzed the indices calculated by the device [23] (pp. 37–48). SI (m/s) is the ratio of aortic length, estimated from height, to the time between the peaks of the forward and reflected waves. The reflection index (RI, %) is the amplitude of the reflected wave expressed as a percentage of the forward wave amplitude. SI is an indirect measure of large artery stiffness. RI characterizes wave reflection and peripheral vascular tone [23,24] (see pp. 45–47 of the AngioCode manual). We also analyzed the peripheral augmentation index normalized to a heart rate (HR) of 75 beats/min (AIp75, %). The predominant waveform type (A, B, or C) served as a categorical variable. The software classifies waveforms according to their shape and the relationship between the early and late systolic components [23] (pp. 37–42). Type C is typical of people under 30 years without CVD, type B of those over 40, and type A of older adults [23]. The device uses the peak amplitudes of the second derivative of the photoplethysmogram to calculate AGI = (b − c − d − e)/a. It estimates vascular age (VA, years) from the relationship between AGI and age established by the manufacturer [23,25] (see pp. 42, 47–48 of the AngioCode manual). Two consecutive measurements with the Meridian DPA showed good repeatability for AGI (intraclass correlation coefficient = 0.84) [20].

We calculated the vascular age difference (ΔVA = VA − chronological age) and residual vascular age (VA_res_ = VA − VA_pred_), where VA_pred_ is the predicted vascular age obtained from a linear regression model fitted to the study sample (VA = β_0_ + β_1_ × age + β_2_ × sex + ε). In a sensitivity analysis, we recalculated VA_res_ with an age × sex interaction in the model. A positive ΔVA indicates that VA exceeds chronological age. A positive VA_res_ indicates that VA exceeds the value expected for a participant’s age and sex.

To assess indirectly whether participants’ PPG profiles were consistent with their age, we compared AGI with the manufacturer’s sex-specific reference values and SI with reference values for the corresponding MAP range [23]. The comparison of AIp75 with reference values for the peripheral augmentation index (AIp) was approximate because the manufacturer does not specify whether AIp was normalized for HR.

### Laboratory measurements

Venous blood was collected in the morning after a 12-hour overnight fast. We measured hematological variables in whole blood anticoagulated with K_3_-EDTA using a BF-6800 automated analyzer (Dirui, China) and determined the erythrocyte sedimentation rate (ESR) by the Panchenkov method. Blood for biochemical assays was allowed to clot for 30 min at room temperature and then centrifuged at 1400 × g for 5 min. We analyzed serum immediately or stored it in aliquots at −80 °C. Biochemical assays were performed on a CS-300B automated analyzer (Dirui, China) with the manufacturer’s reagents.

The primary biochemical measures were uric acid, non-HDL, and TyG. We calculated non-HDL by subtracting high-density lipoprotein cholesterol (HDL-C) from total cholesterol (TC). We calculated TyG from fasting triglycerides (TG) and glucose using the formula TyG = ln[TG (mg/dL) × glucose (mg/dL)] / 2 [26]. We did not use the alternative formula ln[(TG × glucose)/2]. We measured high-sensitivity C-reactive protein (hs-CRP), interleukin-8 (IL-8), and tumor necrosis factor alpha (TNF-α) by solid-phase enzyme-linked immunosorbent assay (Vector-Best, Russia). Exploratory analyses included other hematological and biochemical measures, among them glycated hemoglobin (HbA1c), ferritin, creatinine, total bilirubin, albumin, and total protein.

### Statistical analysis

All analyses were performed in R (version 4.3.1) using RStudio (version 2023.06.1+524). We assessed normality with the Kolmogorov–Smirnov test. Data are presented as means ± standard deviations (SDs) or medians [25th–75th percentiles]. Depending on the distribution, we used Welch’s t-test or the Mann–Whitney U test to compare two groups and one-way analysis of variance or the Kruskal–Wallis test to compare three groups. A one-sample Student’s t-test assessed whether mean ΔVA differed from zero. We compared smoking duration categories between women and men using Fisher’s exact test. Each analysis was restricted to participants with complete data for the relevant variables. No missing values were imputed. We calculated correlations using pairwise complete observations, with Pearson’s coefficient (r) when both variables were normally distributed and Spearman’s coefficient (ρ) otherwise. For 95% confidence intervals (CIs), we used Fisher’s z transformation for Pearson’s coefficients and the nonparametric percentile bootstrap (10,000 resamples with replacement) for Spearman’s coefficients. The 95% CIs for means and linear regression coefficients were based on Student’s t distribution.

We examined associations between age and PPG indices in the full sample and separately in women and men. To test whether the slopes differed by sex, we fitted linear regression models that included age, sex, and their interaction. We centered age at 50 years and used women as the reference group. For AGI, we also assessed whether the difference in slopes persisted after adjustment for height, HR, and MAP.

To assess how age and sex might influence the associations of creatinine and uric acid with PPG indices, we compared unadjusted linear regression models with models adjusted for age, sex, and their interaction. For VA, we also fitted separate models with standardized values of TyG, non-HDL, uric acid, or creatinine. We quantified the contribution of each measure as the increase in the coefficient of determination (ΔR^2^).

In sensitivity analyses, we drew subsamples with equal numbers of women and men (44 of each sex for SI and AIp75, 41 of each sex for AGI). In one procedure, we retained all men with complete data and randomly sampled women without replacement, as in the study by Yang et al. (2026) [27]. In the other, we drew bootstrap samples with replacement within each sex. We refitted the original models 1000 times for each procedure and recorded the magnitude and direction of the sex differences in the slopes of SI and AGI against age and in predicted AIp75 at age 50.

To illustrate how biochemical, anthropometric, hemodynamic, and PPG measures were related, we constructed two exploratory correlation networks. One was based on unadjusted rank correlations and the other on partial rank correlations adjusted for age, sex, and their interaction. We calculated partial correlations between the residuals from linear regressions of the ranked variables on these covariates. For clarity, we plotted only correlations with |ρ| ≥ 0.15.

We considered differences and associations statistically significant at p < 0.05. In the exploratory analyses, we also applied the Benjamini–Hochberg (BH) correction for multiple comparisons separately for each PPG index.

## 3. Results

### 3.1. Participant Characteristics

The PPG study included 166 participants (122 women and 44 men). Table 1 summarizes their demographic characteristics, anthropometric measurements, and BP.

**Table 1.** Demographic, anthropometric, and hemodynamic characteristics of the study participants.

| **Measure** | **n** | **All** | **Women** | **Men** | **p,<br>Men vs Women** |
|---|---|---|---|---|---|
| **Age,** years | 166 | 48.40 ± 5.34 | 48.61 ± 5.25 | 47.84 ± 5.62 | 0.433 |
| **Height,** cm | 158 | 166.00 [162.00–173.75] | 164.00 [160.00–167.00] | 179.50 [173.00–183.00] | **<0.001** |
| **Weight**, kg | 158 | 67.00 [59.00–80.00] | 62.00 [57.00–72.00] | 84.00 [77.25–94.00] | **<0.001** |
| **BMI,** kg/m<sup>2</sup> | 158 | 24.84 ± 4.10 | 24.28 ± 4.22 | 26.35 ± 3.37 | **0.002** |
| **WC,** cm | 138 | 81.36 ± 12.55 | 77.05 ± 10.04 | 94.03 ± 10.54 | **<0.001** |
| **HC,** cm | 136 | 98.50 [95.00–105.00] | 98.00 [95.00–104.75] | 103.00 [98.00–106.00] | 0.156 |
| **WHR** | 136 | 0.81 ± 0.10 | 0.77 ± 0.06 | 0.93 ± 0.07 | **<0.001** |
| **SBP,** mmHg | 164 | 120.00 [110.00–125.00] | 115.00 [105.00–120.00] | 120.00 [120.00–132.50] | **<0.001** |
| **DBP,** mmHg | 164 | 70.00 [70.00–80.00] | 70.00 [65.00–80.00] | 80.00 [77.50–87.50] | **<0.001** |
| **MAP,** mmHg | 164 | 92.37 ± 10.64 | 89.77 ± 10.03 | 99.67 ± 8.85 | **<0.001** |

Note. Values are means ± SD or medians [25th–75th percentiles]. For each measure, n is the number of observations. BMI, body mass index; WC, waist circumference; HC, hip circumference; WHR, waist-to-hip ratio; SBP, systolic blood pressure; DBP, diastolic blood pressure; MAP, mean arterial pressure.

Smoking status was known for 163 participants (98.2%). Of these, 18.4% were current smokers, 19.0% were former smokers, and 62.6% had never smoked. Among women, 14.3% currently smoked and 71.4% had never smoked. The corresponding proportions among men were 29.5% and 38.6%. Former smokers who reported an exact duration had smoked for 11.71 ± 7.79 years (n = 14). Of the 29 who provided exact or categorical responses, 23 (79.3%) had smoked for ≥5 years. Neither measure differed significantly by sex (p = 0.330 and p = 0.183, respectively). Among former smokers with data on smoking intensity (n = 28), men had smoked more cigarettes per day than women (16.93 ± 7.63 vs. 6.36 ± 5.24, p < 0.001).

### 3.2. PPG Indices

Table 2 presents the main PPG indices.

**Table 2.** Indices derived from finger pulse wave contour analysis in women and men.

| **Index** | **All<br>n = 166** | **Women<br>n = 122** | **Men<br>n = 44** | **p,<br>Men vs. Women** |
|---|---|---|---|---|
| **SI**, m/s | 7.89 ± 0.83 | 7.83 ± 0.88 | 8.04 ± 0.63 | 0.10 |
| **RI**, % | 30.74 ± 12.28 | 31.40 ± 12.96 | 28.91 ± 10.13 | 0.21 |
| **AIp75**, % | 8.10 ± 12.06 | 11.39 ± 10.55 | -1.02 ± 11.35 | **<0.001** |
| **AGI** | -0.60 [-0.80–-0.40] | -0.60 [-0.70–-0.30] | -0.80 [-0.90–-0.60] | **<0.001** |
| **VA**, years | 49.39 ± 11.76 | 52.16 ± 11.54 | 41.77 ± 8.67 | **<0.001** |
| **ΔVA**, years | 0.98 ± 10.76 | 3.60 ± 10.01 | −6.21 ± 9.45 | **<0.001** |

Note. Values are means ± SD or medians [25th–75th percentiles]. For each index, n is the number of observations. SI, stiffness index; RI, reflection index; AIp75, peripheral augmentation index normalized to a heart rate of 75 beats/min; AGI, aging index; VA, estimated vascular age; ΔVA, estimated vascular age minus chronological age.

In the full sample, mean ΔVA did not differ significantly from zero (0.98 years, 95% CI −0.69 to 2.66, p = 0.249). On average, estimated vascular age was 3.60 years above chronological age in women (95% CI 1.78 to 5.43) and 6.21 years below it in men (95% CI for ΔVA −9.12 to −3.30). Both differences were significant (p < 0.001).

Mean VA_res_ was zero both in the full sample and within each sex, as expected from the properties of linear regression residuals.

### 3.3. Associations of PPG Indices with Age

In the full sample, age correlated positively with RI, AIp75, AGI, and VA (Table 3). The strongest correlations were with AGI and VA.

**Table 3.**
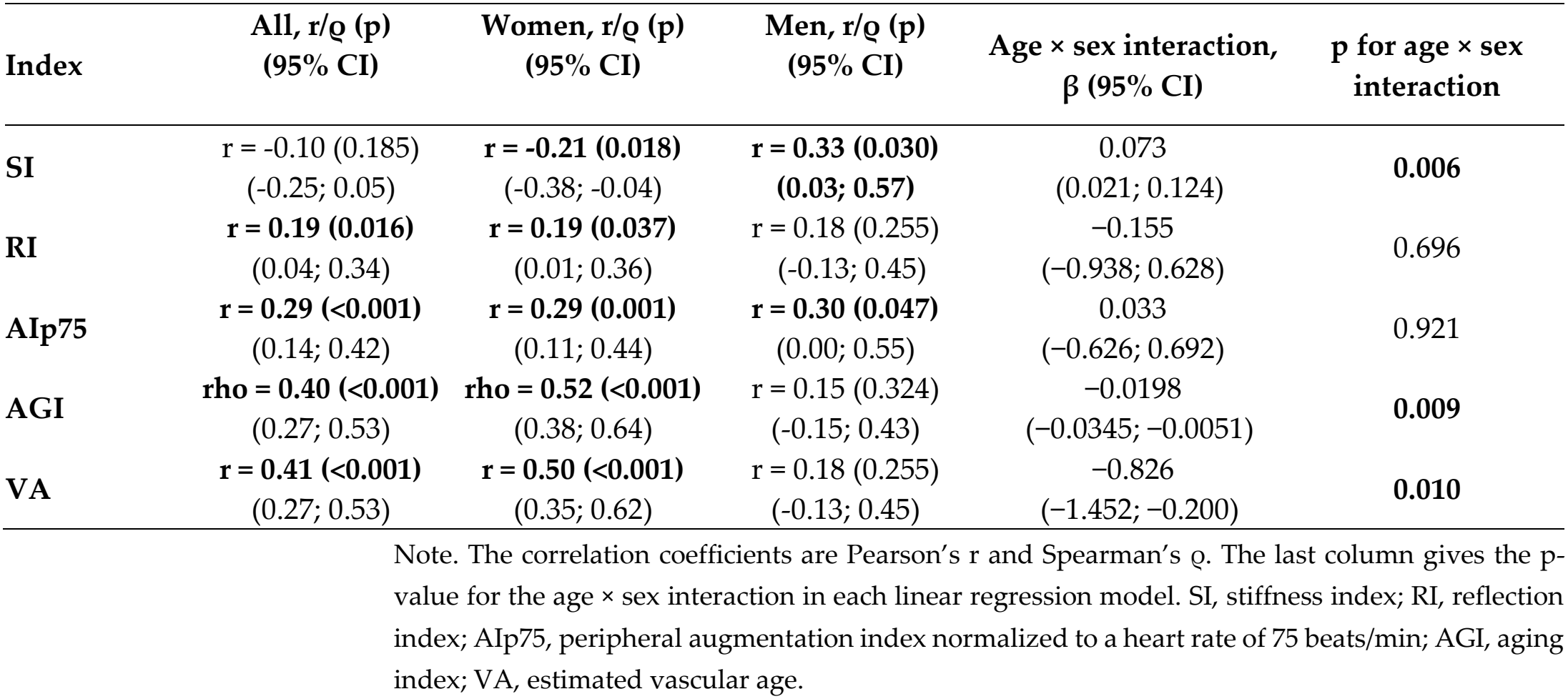
Correlations of PPG indices with chronological age and tests for age × sex interactions.

The associations of RI and AIp75 with age were similar in women and men. SI correlated negatively with age in women and positively in men. Only women showed significant positive correlations of AGI and VA with age. The age × sex interaction was significant for SI, AGI, and VA. Figure 1 shows how SI and RI varied with age, and Figure 2 shows the corresponding patterns for AIp75 and AGI.

**Figure 1.**
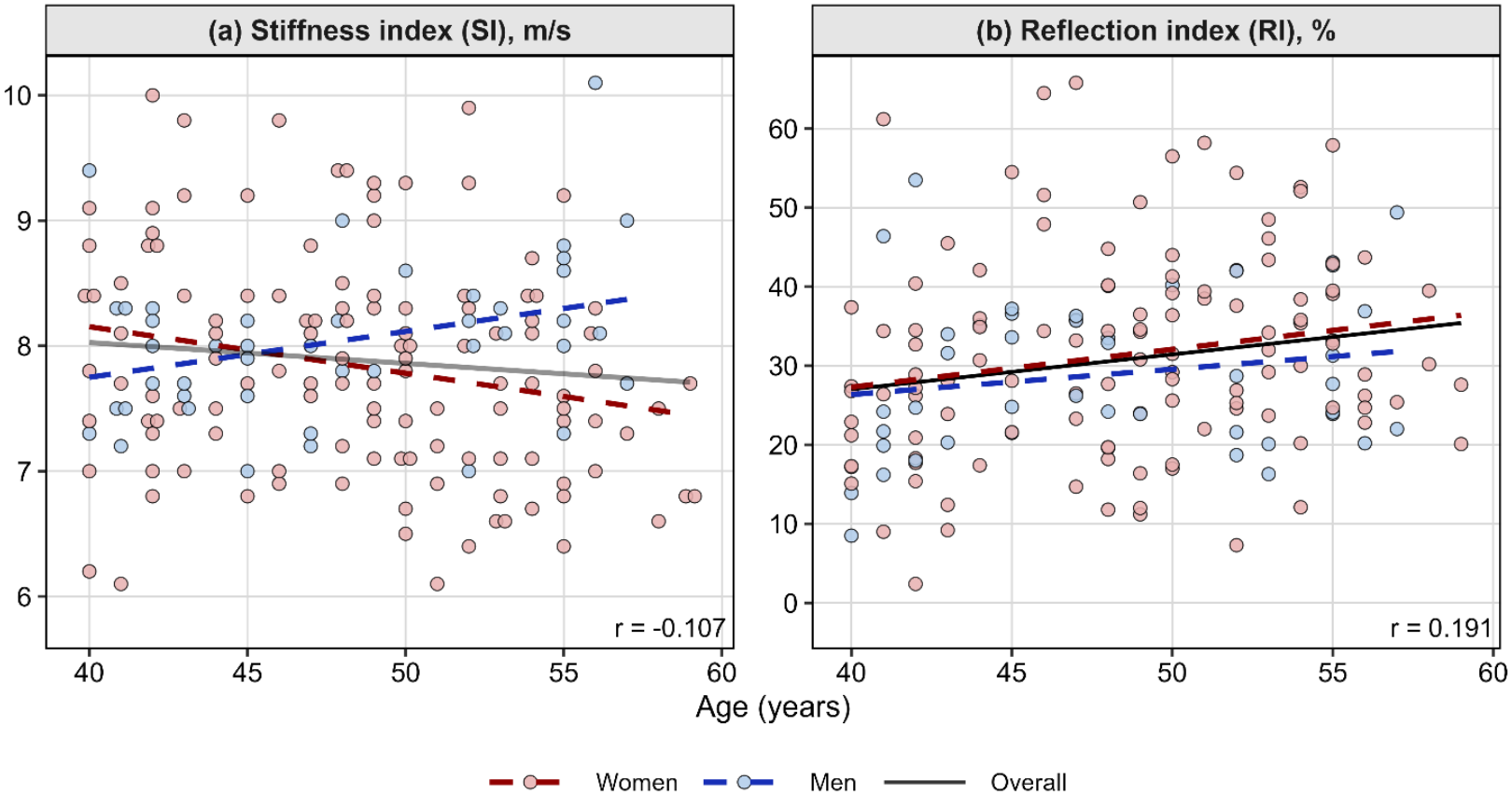
Stiffness index (a) and reflection index (b) by age in women and men. Note. The colored dashed lines show the fitted linear regressions for women and men. The solid black line shows the fit for the full sample.

**Figure 2.**
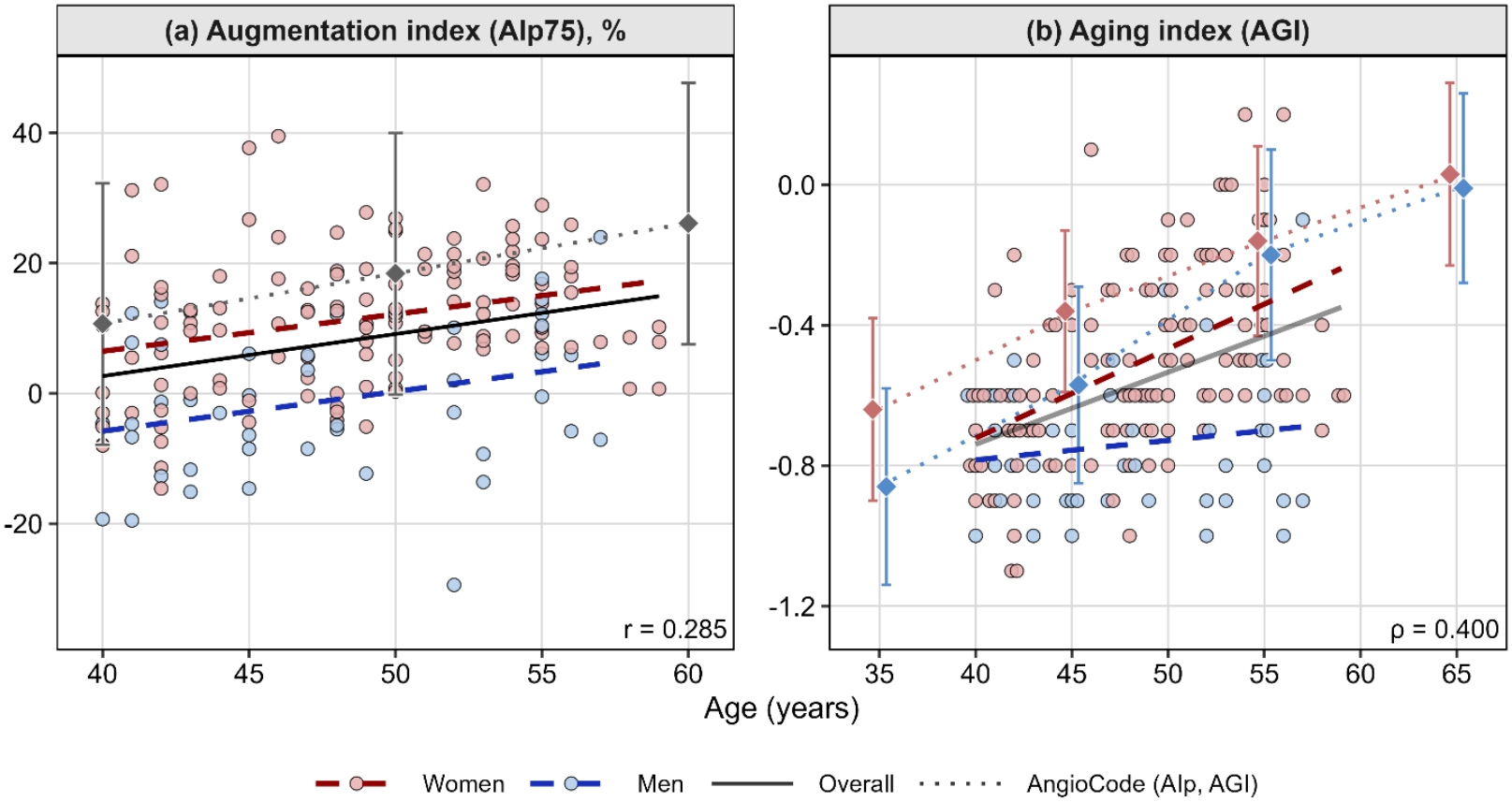
Peripheral augmentation index (a) and aging index (b) by age in women and men, with reference values. Note. The colored dashed lines show the fitted linear regressions for women and men. The solid black line shows the fit for the full sample. The dotted lines show the AngioCode reference values [23], and the vertical bars show the reference intervals given in the AngioCode manual [23].

The fitted lines for AIp75 in the full sample and AGI in women appeared to follow the upward trend of the reference curves but lay below them. SI in the full sample did not show the increase with age seen in the reference data.

The sex difference in the slope of AGI against age persisted after adjustment for height, HR, and MAP (interaction β = −0.0181, 95% CI −0.0332 to −0.0030, p = 0.019, n = 155). When we balanced the numbers of women and men by sampling without replacement, the direction of each sex difference remained the same in all 1000 replicates. Median sex differences were close to the original estimates for the slopes of SI (+0.0733 vs. +0.0726 m/s per year) and adjusted AGI (−0.0183 vs. −0.0181 per year) against age, and for predicted AIp75 at age 50 (−11.93 vs. −11.90 percentage points). The direction of the sex difference was unchanged in 98.6% of bootstrap replicates for SI, 97.3% for AGI, and 100% for AIp75.

### 3.4. Associations of PPG Indices with Anthropometric Measures and Blood Pressure

Height correlated positively with SI (ρ = 0.250) and negatively with AIp75, AGI, VA, and ΔVA (ρ from −0.479 to −0.327, all p < 0.01). The latter four indices also showed weak negative correlations with body weight. AIp75 correlated inversely with WC and WHR, and ΔVA correlated inversely with WHR (r from −0.265 to −0.224, all p < 0.01). RI correlated positively with DBP (ρ = 0.305, 95% CI 0.162 to 0.437), MAP (r = 0.278), and SBP (ρ = 0.220), with p < 0.01 for all three correlations.

### 3.5. Associations of PPG Indices with Biochemical Measures

Non-HDL, TyG, and uric acid did not differ significantly across pulse waveform types (p = 0.927, 0.125, and 0.308, respectively). Neither non-HDL nor TyG correlated significantly with any PPG index (absolute correlation coefficients ≤0.121, all p > 0.12). Uric acid correlated negatively with AIp75, AGI, VA, and ΔVA (coefficients from −0.233 to −0.189, all p < 0.02). Its correlations with SI, RI, and VA_res_ were nonsignificant (p ≥ 0.48). No PPG index correlated significantly with hs-CRP (n = 101–106) or TNF-α (n = 29–32). The positive Pearson correlation between IL-8 and SI (r = 0.499, 95% CI 0.005 to 0.798, p = 0.049, n = 16) was no longer significant when assessed with Spearman’s coefficient (ρ = 0.399, p = 0.126).

Before correction for multiple comparisons, RI correlated positively with HbA1c (ρ = 0.358, p = 0.008), ferritin (ρ = 0.283, p = 0.040, n = 53 for both), and TC (ρ = 0.180). AIp75 correlated positively with HDL-C (ρ = 0.197). Glucose correlated negatively with AGI, VA, and ΔVA (ρ from −0.207 to −0.159). Creatinine correlated negatively with AIp75, AGI, VA, ΔVA, and RI (ρ = −0.345, −0.322, −0.335, −0.264, and −0.162, respectively), and total bilirubin correlated negatively with AIp75, AGI, VA, and ΔVA (ρ from −0.212 to −0.163). SI correlated positively with albumin and total protein (ρ = 0.211 and 0.193, respectively). ESR correlated negatively with SI and positively with AGI and VA (ρ = −0.191, 0.166, and 0.157, respectively). All these correlations had p < 0.05. Of the associations with laboratory measures, only the correlations of creatinine with AIp75, AGI, VA, and ΔVA remained significant after BH correction.

After adjustment for age, sex, and their interaction, the associations of creatinine and uric acid with AIp75, AGI, and VA weakened and were no longer statistically significant. For example, the standardized regression coefficient for creatinine in the AIp75 model changed from −0.356 (95% CI −0.501 to −0.212) to −0.092 (95% CI −0.256 to 0.072). When added individually to a model with age, sex, and their interaction, TyG, non-HDL, uric acid, and creatinine each increased R^2^ for VA by at most 0.45 percentage points (Table 4).

**Table 4.** Associations of biochemical measures with estimated vascular age.

| **Measure** | **Unadjusted β** | **p** | **Adjusted β (95% CI)** | **p** | **ΔR<sup>2</sup>, pp** |
|---|---|---|---|---|---|
| **TyG** | 0.30 | 0.751 | 0.66 (−0.98; 2.29) | 0.429 | 0.27 |
| **Non-HDL** | 1.34 | 0.151 | 0.83 (−0.76; 2.42) | 0.305 | 0.45 |
| **Uric acid** | −2.29 | 0.013 | 0.15 (−1.77; 2.08) | 0.875 | 0.01 |
| **Creatinine** | −3.79 | <0.001 | −0.65 (−2.53; 1.23) | 0.494 | 0.20 |

Note. β is the difference in estimated vascular age (years) associated with an increase of one standard deviation in the biochemical measure. The adjusted models included chronological age, sex, and their interaction. We fitted a separate model for each biochemical measure. ΔR<sup>2</sup> is the increase in the proportion of variance explained, in percentage points (pp), relative to the model with age, sex, and their interaction alone.

VA_res_ did not correlate significantly with TyG, non-HDL, uric acid, creatinine, or MAP (|ρ| ≤ 0.119, all p > 0.13). Including the age × sex interaction in the calculation of VA_res_ had little effect on these correlations (|Δρ| ≤ 0.034).

### 3.6. Relationships among Biochemical, Anthropometric, Hemodynamic, and PPG Measures

To summarize the individual associations, we compared the correlation networks before and after accounting for differences in age and sex (Figure 3).

**Figure 3.**
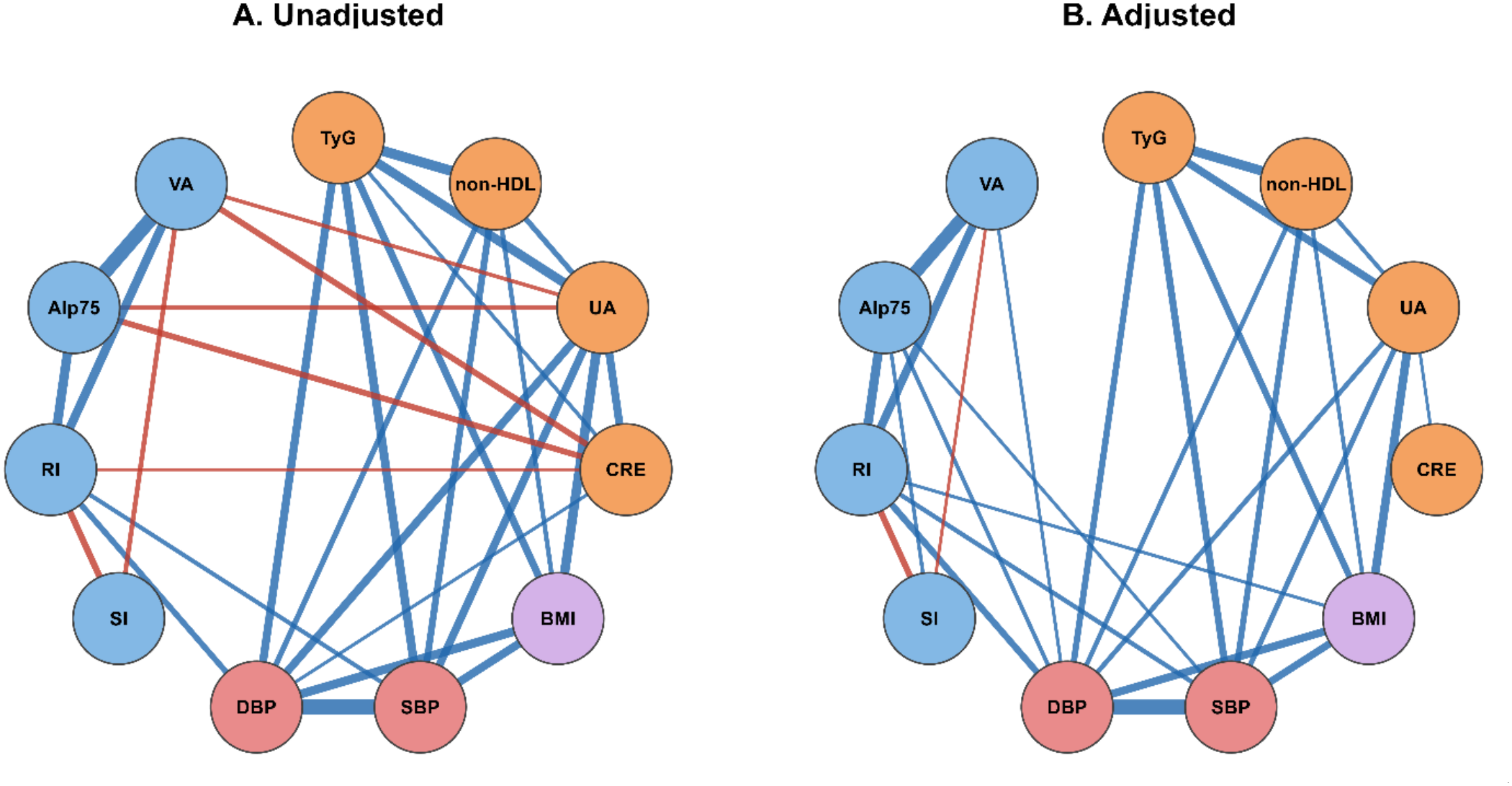
Correlation networks before (A) and after (B) adjustment for age, sex, and their interaction. Note. Node color identifies biochemical (orange), anthropometric (purple), hemodynamic (pink), and photoplethysmography (light blue) measures. Blue lines indicate positive correlations and red lines negative correlations. Line width reflects the absolute value of the correlation coefficient. Only correlations with |ρ| ≥ 0.15 are shown.

In the unadjusted network, five of the 16 correlations between biochemical measures and PPG indices met the threshold for display (Figure 3A). After adjustment for age, sex, and their interaction, the largest absolute correlation coefficient between these two groups of measures fell from 0.320 to 0.111 (Figure 3B).

### 3.7. Associations of PPG Indices and Blood Pressure with Smoking

Neither PPG indices nor BP differed significantly by smoking status (p ≥ 0.192). Among current smokers, years of smoking correlated positively with AGI (r = 0.440), VA (r = 0.447), and VA_res_ (r = 0.510, 95% CI 0.153 to 0.749, all p < 0.025, n = 26). Cigarettes smoked per day correlated positively with SBP, DBP, and MAP (r = 0.54–0.56, all p < 0.005, n = 26). Smoking duration showed no significant association with ΔVA or BP, and smoking intensity showed no significant association with any PPG index. Among former smokers, smoking duration was unrelated to PPG indices or BP whether analyzed as a continuous variable (n = 14) or in categories (<5 and ≥5 years, n = 29). Time since quitting (n = 29) correlated positively with AIp75, AGI, and VA (r = 0.414, 0.381, and 0.379, with p = 0.026, 0.041, and 0.042, respectively). We found no other significant associations with PPG indices or BP.

## 4. Discussion

The associations among TyG, non-HDL, and uric acid that we previously observed in the original sample [1] were also evident in the subgroup that underwent PPG (Figure 3). Neither TyG nor non-HDL correlated significantly with PPG indices. Interpreting the associations with uric acid required taking both age and sex into account. Pulse waveform characteristics were more closely related to age and sex, and RI to BP. Despite their similar chronological ages, women had higher AIp75, AGI, and estimated vascular age than men.

In contrast to the findings of Millasseau et al. (2002) [19] in adults aged 21–68 years, we found no overall association between SI and age. The weak associations observed in women and men ran in opposite directions. Most SI values fell within the AngioCode reference intervals for ages 41–54 years [23], with considerable overlap across MAP categories.

Sex differences in AIp75 were mainly apparent in the level of the index. The regression lines had similar positive slopes, but the line for men lay below that for women. In both sexes, the increase in AIp75 with age appeared to follow the trend for AIp near the lower limits of the reference intervals. At age 50, the estimated values were 12.2% in women and 0.3% in men, compared with a reference value of 18.43% [23]. Sex differences in AIp75 have also been reported in young adults aged 19–27 years. Women with overweight or class I obesity had higher AIp75 than women of normal weight. No such difference was observed in men [28].

In women, AGI increased with age along the lower limits of the reference intervals. In men, AGI showed no statistically significant association with age. At older ages, the men’s fitted AGI values fell further below the reference curve, suggesting a “younger” vascular profile. Takazawa et al. (1998) [25] also reported higher AGI in women. Tuktarov et al. (2020) [16] found a positive association between AGI and age in men across a wider age range (20–92 years).

VA is derived from AGI, and the difference between VA and chronological age does not measure how quickly an individual’s arteries are aging. In women, VA exceeded chronological age by an average of 3.60 years, even though the AGI regression line lay near the lower limits of the age-specific reference intervals for women (Figure 2b). This discrepancy is difficult to explain. The manufacturer provides separate AGI reference values for women and men but does not disclose the algorithm used to calculate VA or specify whether it accounts for sex [23] (pp. 42, 48). Overall, the PPG indices showed no consistent shift toward an “older” vascular profile at the group level. This finding does not rule out EVA in individual participants.

The criteria^1^ used by Tuktarov et al. (2020) [16] to identify the EVA phenotype are ambiguous, and there are no widely accepted age- and sex-specific cutoffs for PPG markers. We therefore used two continuous indicators of premature vascular aging (ΔVA and VA_res_) and compared PPG indices with age-specific reference values. The difference of nearly 10 years in mean ΔVA between women and men illustrates the value of also calculating VA_res_. Most biochemical measures showed no association with either estimate of “excess” vascular age. In particular, the inverse association of uric acid with ΔVA was absent for VA_res_ and may have reflected sex differences. The few weak correlations we observed were difficult to interpret biologically.

Selection may help explain why men had relatively favorable AIp75 and AGI values despite their less favorable biochemical profile in the original sample. In Russia, for example, hypertension is less common in women aged 45–54 years than in men of the same age (53.7% vs. 59.9%), although the difference nearly disappears by ages 55–64 years [29]. If women were more likely to meet the eligibility criteria, selection may have been less pronounced among women. Older men who were eligible and volunteered may have differed more from their peers, particularly in habits that help maintain good health. This could partly explain both the underrepresentation of men and the relatively favorable AGI values among the older men in our sample. Balancing the numbers of women and men confirmed that the direction of the sex differences was robust, although systematic differences in group composition may have persisted. We did not assess the contribution of the menopausal transition. Neither index showed an obvious change in slope with age in women.

The positive association between height and SI is partly inherent in the calculation of SI, since height is used to estimate the distance traveled by the pulse wave [19,23]. The inverse associations of height with AIp75 and AGI may reflect sex differences, although an inverse association with AGI has also been reported after adjustment for sex, age, and other factors [13]. In our sample, the sex difference in the slope of AGI against age persisted after adjustment for height, HR, and MAP.

The association of RI with BP was strongest for DBP (ρ = 0.305). This is consistent with the dependence of RI on peripheral vascular tone. RI increases after administration of angiotensin II and decreases after administration of nitroglycerin [24]. Associations of RI with DBP and MAP have been reported in healthy volunteers [30]. In a study of men, RI was higher in those with isolated diastolic hypertension, whereas AIp75 and VA were higher only in those with combined systolic and diastolic hypertension [31]. The nominal associations of RI with HbA1c and TC in our study may partly reflect their relationships with BP. Neither association remained significant after BH correction, and TyG and non-HDL, both more closely related to BP, showed no correlation with RI.

Previous studies have linked SI and RI to TC and low-density lipoprotein cholesterol [30], SI to non-HDL and other lipid measures [32], and indices derived from the second derivative of the photoplethysmogram to dyslipidemia and impaired glucose metabolism [33]. Long-term trajectories of TyG have been associated with arterial stiffness assessed by brachial–ankle pulse wave velocity [34]. Hypertriglyceridemia and hyperglycemia have also been associated with the EVA phenotype defined by PPG [16]. In one multivariable analysis, however, SI was associated with age and BP but showed no association with glucose or lipids [35]. In another study, sex-specific associations of apolipoprotein B (ApoB) and TG with PPG indices lost significance after adjustment for SBP [36]. The evidence linking PPG indices to biochemical markers is therefore mixed.

Non-HDL, TyG, and most other biochemical measures did not differ significantly among participants with type A, B, or C waveforms. Most metabolic measures also showed no significant correlations with quantitative PPG indices. These findings are striking given the prevalence of metabolic abnormalities in the original sample, where 70.1% of participants had non-HDL >3.4 mmol/L [1], and the association of higher baseline non-HDL and ApoB concentrations with a more rapid increase in carotid IMT [37]. Like Brillante et al. (2008) [30], we found a positive correlation between RI and TC, although it was weaker in our study (ρ = 0.18 vs. 0.33) and lost significance after BH correction.

The weak associations between biochemical measures and PPG indices may reflect the different timescales of the underlying processes. A single measurement of circulating metabolites cannot establish how long a metabolic abnormality has been present. Elastin in the arterial wall turns over slowly, allowing chemical modifications to accumulate over time. For example, AGEs accumulate with age in elastin from morphologically normal regions of the human thoracic aorta [38]. Pulse waveform characteristics, in turn, also depend on vascular tone at the time of measurement [24].

In the EVA model proposed by Saz-Lara et al. (2023) [39], HbA1c and AGEs contribute directly to a composite measure of vascular aging alongside pulse wave velocity and pulse pressure. We estimated vascular age independently of the biochemical measures, which allowed us to examine how closely the two were related. Once the model accounted for age, sex, and their interaction, adding any single biochemical measure increased the proportion of explained variance in VA by no more than 0.45 percentage points (Table 4).

Unlike TyG and non-HDL, uric acid correlated significantly with several PPG indices, although the direction of these associations was opposite to that expected. Previous studies have reported a positive association between uric acid concentrations and arterial stiffness [40,41]. In our sample, uric acid showed no significant association with SI, RI, or VA_res_. Higher uric acid concentrations were associated with lower AIp75, AGI, VA, and ΔVA. This pattern may indirectly reflect sex differences. Men had higher uric acid concentrations in the original study [1] and lower AIp75 and AGI in the present PPG subgroup.

Sex differences may also explain the inverse associations of creatinine with AIp75, AGI, VA, and ΔVA that remained significant after BH correction. In the original study [1], men had higher concentrations of both creatinine and uric acid. In people with hypertension, creatinine was independently associated with cfPWV but showed no independent association with AGI or the augmentation index measured by finger PPG [42].

Sex differences in metabolic profiles arise largely from hormonal and genetic influences on metabolism [43,44]. For some biochemical measures, the magnitude of these differences varies with age. In one study, sex differences in creatinine concentrations remained relatively stable across age groups, whereas uric acid concentrations in women tended to rise from around the age of menopause [45]. In our study, adjustment for age, sex, and their interaction substantially weakened the associations of both metabolites with AIp75, AGI, and VA. Uric acid and creatinine accounted for all five links between biochemical measures and PPG indices in the unadjusted correlation network (Figure 3A). After adjustment for age, sex, and their interaction, none of the 16 correlations between the two groups of measures reached the threshold for display (Figure 3B).

Few PPG indices were associated with inflammatory markers. Ferritin, which reflects body iron stores and can increase during inflammation [46], showed a nominally significant positive correlation only with RI (ρ = 0.283). Some previous studies have linked PPG indices to inflammation. In one study, SI was independently associated with leukocyte count, IL-1 receptor antagonist, hematocrit, and, in women, fibrinogen [47]. In our study, the weak nominal associations of ESR with SI, AGI, and VA lost significance after BH correction. In the absence of other significant associations with inflammatory markers, these findings offer little evidence of a systemic inflammatory response accompanying changes in vascular function.

A single laboratory assessment tells us little about the duration of metabolic abnormalities. For smoking, however, questionnaire responses allowed us to estimate both the duration and intensity of exposure. Among current smokers, years of smoking correlated positively with AGI and VA, whereas cigarettes smoked per day correlated positively with SBP, DBP, and MAP. Of particular relevance to EVA was the positive correlation between smoking duration and VA_res_ (r = 0.510). Longer smoking duration was associated with higher estimated vascular age relative to the value expected for age and sex. Smoking duration showed no significant association with ΔVA. We found no convincing associations between PPG indices and the biochemical risk factors examined here. Smoking may therefore affect the vasculature through biochemical mechanisms that these markers do not capture. Tuktarov et al. (2020) [16] reported an association between smoking and the PPG-defined EVA phenotype in men. Among former smokers in our study, time since quitting correlated positively with AIp75, AGI, and VA. Hahad et al. (2023) [48], by contrast, found an inverse association between time since quitting and the finger augmentation index measured by a different method. Our findings may reflect differences in age and previous tobacco exposure. Smokers also made up only a small proportion of our sample.

If instrument-based markers of vascular aging reflect the cumulative effects of exposure to risk factors [49], the relatively favorable PPG indices in our sample may indicate that some aspects of vascular function remain intact despite an adverse biochemical profile. The lack of convincing evidence linking metabolic abnormalities to systemic inflammation in our earlier study [1] is consistent with this interpretation. How strongly the association between biochemical and vascular changes depends on the duration of metabolic abnormalities remains an open question.

### Study Limitations

The cross-sectional design precludes causal inference and does not allow us to estimate individual rates of vascular aging. Without a direct measure of aortic stiffness and a validated PPG criterion for EVA, we could not reliably classify participants as having this phenotype. Participants who reported no previous diagnosis may still have had subclinical vascular changes.

Voluntary participation may have introduced self-selection bias and limits the generalizability of our findings to the wider population of apparently healthy middle-aged adults. A further source of bias is that PPG results were available for only a subset of those examined. The confidence intervals quantify statistical uncertainty in the estimates but do not account for potential selection bias.

Estimates for men were less precise because fewer men participated. Analyses with equal numbers of women and men confirmed the direction of the observed differences, but a larger sample of men is still needed. The small numbers of observations for some biochemical markers, particularly TNF-α and IL-8, and for smoking characteristics limited our ability to detect weak or moderate associations. The exploratory findings require confirmation in independent studies.

## 5. Conclusions

In apparently healthy residents of Karelia aged 40–59 years, an adverse biochemical profile coexisted with relatively well-preserved arterial function as assessed by finger PPG. The biochemical markers of cardiometabolic risk were closely interrelated, yet we found no evidence of the expected associations with signs of premature vascular aging. Of the risk factors examined, BP was the most consistently associated with pulse waveform characteristics.

The associations of PPG indices with age differed markedly by sex. The lack of an overall association between SI and age masked opposite trends in women and men, whereas the increase in AGI with age was evident mainly in women. These findings support the use of separate age-specific reference values for women and men when assessing vascular aging by PPG.

Smoking intensity and duration differed in their vascular and hemodynamic correlates. The number of cigarettes smoked per day was associated with BP, whereas longer smoking duration was associated with higher estimated vascular age relative to the value expected for chronological age and sex.

In some apparently healthy middle-aged adults, metabolic abnormalities may precede functional changes in the arterial wall detectable by PPG. If so, among people with similar current levels of biochemical risk factors, we would expect more pronounced signs of vascular aging in those who have had metabolic abnormalities for longer. Longitudinal studies could test this hypothesis and help clarify the early stages of vascular aging.

## Author Contributions

Conceptualization, D.S.P. and T.A.M.; methodology, D.S.P., T.A.M., and N.A.I.; investigation, D.S.P., and T.A.M.; data curation, D.S.P. and T.A.M.; formal analysis, D.S.P.; participant examination and recruitment, N.A.I.; writing – original draft preparation, D.S.P.; writing – review and editing, N.A.I. and L.A.L.; visualization, D.S.P.; resources and funding acquisition, L.A.L.; supervision, L.A.L.; project administration, T.A.M. All authors have read and agreed to the published version of the manuscript.

## Institutional Review Board Statement

The study was conducted in accordance with the ethical principles of the World Medical Association’s Declaration of Helsinki. The study protocol was reviewed and approved by the Medical Ethics Committee of Petrozavodsk State University and the Ministry of Health of the Republic of Karelia (Protocol No. 6, dated 11 February 2026).

## Informed Consent Statement

All participants gave informed consent to take part in the study and provided written informed consent for the use of their biological samples, clinical data, and medical histories in research.

## Data Availability Statement

The data presented in this study are available from the corresponding author upon reasonable request. The data are not publicly available due to participant privacy considerations.

## Acknowledgments

The authors thank lead biologist V.V. Rodionova and nurses A.A. Polyakova and N.N. Alyakhnovich for their expert assistance in organizing sample collection and working with study participants. During the preparation of this manuscript, the authors used ChatGPT (OpenAI, Astra 6.3) to translate the manuscript from Russian into English. The prompts instructed the AI tool to preserve the scientific meaning of the original text. The authors reviewed and edited the translated text and take full responsibility for the content of the publication.

## Abbreviations

The following abbreviations are used in this manuscript:

AGI: Aging index
AIp: Peripheral augmentation index
AIp75: Peripheral augmentation index normalized to a heart rate of 75 beats per minute
ApoB: Apolipoprotein B
BH: Benjamini–Hochberg
BMI: Body mass index
BP: Blood pressure
cfPWV: Carotid–femoral pulse wave velocity
CVD: Cardiovascular disease
DBP: Diastolic blood pressure
ESR: Erythrocyte sedimentation rate
EVA: Early vascular aging
HbA1c: Glycated hemoglobin
HC: Hip circumference
HDL-C: High-density lipoprotein cholesterol
HR: Heart rate
hs-CRP: High-sensitivity C-reactive protein
IL-8: Interleukin-8
IMT: Intima–media thickness
MAP: Mean arterial pressure
non-HDL: Non-high-density lipoprotein cholesterol
PPG: Photoplethysmography
RI: Reflection index
SBP: Systolic blood pressure
SI: Stiffness index
TC: Total cholesterol
TG: Triglycerides
TNF-α: Tumor necrosis factor alpha
TyG: Triglyceride–glucose index
UA: Uric acid
VA: Vascular age
ΔVA: Difference between vascular and chronological age
VA_res_: Residual vascular age
WC: Waist circumference
WHR: Waist-to-hip ratio

## Disclaimer/Publisher’s Note

The statements, opinions and data contained in all publications are solely those of the individual author(s) and contributor(s) and not of MDPI and/or the editor(s). MDPI and/or the editor(s) disclaim responsibility for any injury to people or property resulting from any ideas, methods, instructions or products referred to in the content.

## Footnotes

1 In the abstract, the authors define EVA as an AGI above the 90th percentile for age [16] (p. 356). In the Results, they define it as a VA two standard deviations from the mean [16] (p. 358). The article does not explain why the two criteria should be considered equivalent.

